# Development and Internal Validation of Prediction Models for Health-Related Quality of Life and Disability at 6 and 12 Months Following Major Trauma

**DOI:** 10.64898/2026.12.23.26370474

**Authors:** Zemedu Ferede, Elizabeth Wake, Kate Dale, Martin Wullshleger, Beat Schmutz, Michael Schuetz, Dylan Flaws, Susanna M Cramb

**Author notes:** Corresponding Author details: Zemedu Ferede, Jamieson Trauma Institute, Metro North Health, Brisbane, Queensland, Australia, (Alternative, Level 13, Block 7, Royal Brisbane and Women’s Hospital, HERSTON QLD 4029.

## Abstract

**Background:** Post-discharge recovery after major trauma is highly variable and substantial, yet follow-up systems lack tools to identify patients at risk of poor recovery outcomes, resulting in either universal or no follow-up, leading to system overload or missed disability, respectively. This study aimed to develop and internally validate prediction models for long-term health-related quality of life (HRQoL) and disability after major trauma.

**Methods:** A retrospective study of adult major trauma patients at a Level 1 trauma centre was conducted. Participants were adults ≥18 with Injury Severity Score (ISS) ≥12 who survived to discharge. Predictors from the trauma registry were used, with HRQoL and disability outcomes assessed at 6 and 12 months. Regression models were developed and evaluated using 1,000 bootstrap resamples, compared via optimism-corrected metrics (root mean squared error (RMSE), R^2^, calibration), and clinical utility was assessed by decision curve analysis and an online risk calculator.

**Results:** A total of 508 patients were enrolled at baseline, with follow-up at 6 months (n=413) and 12 months (n=383). Elastic-net penalised regression was selected as the final modelling approach for all outcomes. Key prognostic factors included baseline health status, sociodemographic characteristics, injury severity, hospital care variables, and early post-discharge transition indicators such as discharge destination. For 12-month outcomes, measures of recovery status at 6 months were among the strongest predictors. Models showed modest predictive performance at 6 months and moderate-to-good performance at 12 months. After sample bootstrapping, optimism-corrected R^2^ ranged from 0.16 to 0.22 at 6 months and from 0.42 to 0.64 at 12 months. Optimism-corrected calibration slopes ranged from 0.85 to 0.91 at 6 months and from 0.96 to 0.98 at 12 months, indicating some overfitting at 6 months and close-to-ideal calibration at 12 months. Decision curve analysis demonstrated net benefit over treat-all and treat-none strategies across clinically relevant thresholds.

**Conclusions:** Long-term recovery following major trauma, including HRQoL and disability, can be predicted with useful accuracy using routinely collected information available by hospital discharge and during early recovery. Internal validation demonstrated stable performance, good calibration, and potential clinical utility, supporting external validation and further evaluation of risk-based follow-up strategies.

## Introduction

Contemporary trauma systems improve survival, but there’s limited understanding of post-discharge recovery (Alharbi et al., 2021; Salim et al., 2023). Follow-up studies show that physical, psychological, and social impairments can persist for months or years after discharge from the hospital following serious injury (Gabbe et al., 2017; Martino et al., 2020; Wake et al., 2024). Survivors often face unmet informational needs and inconsistent follow-up, exposing gaps in post-discharge care (Collins et al., 2023; Finstad et al., 2021; Moksnes et al., 2024). These gaps delay problem recognition, raise healthcare costs, worsen distress, and widen disparities, especially for disadvantaged, older women, and diverse groups facing post-discharge barriers (Bath et al., 2024; Evans et al., 2018; Finstad et al., 2021; Gabbe et al., 2017). Together, they delay recovery, lower the quality of life, prolong illness, and increase the risk of late mortality, burdening health systems and reducing societal productivity (Bath et al., 2024; Evans et al., 2018; van der Vlegel et al., 2021).

The trauma care community has recognised monitoring long-term outcomes as vital to the trauma system since the early 2000s (Flores et al., 2025; Gabbe et al., 2006). However, routine integration into trauma care pathways remains limited due to the system’s focus on acute care, funding constraints, and rising service demands driven by a growing number of survivors (Ilkhani et al., 2024; Salim et al., 2023; Wake et al., 2024). Existing follow-up programmes primarily target individuals with major injuries, as identified by the Injury Severity Score (ISS) (Dale et al., 2024; Gabbe et al., 2006). However, the ISS predicts mortality well but is limited in its ability to predict psychosocial or functional outcomes (Aydogdu et al., 2023; Boals et al., 2017; Versluijs et al., 2022). Even among major injuries, recovery outcomes vary widely, with some recovering well while others do not. The challenge is that it is often hard to tell at discharge, which forces the system to follow an all-or-none approach due to a lack of tools for targeted intervention (Gabbe et al., 2017; Ringburg et al., 2011). While existing trauma follow-up systems offer valuable population-level data, they offer limited insight into individual long-term recovery trajectories (Gabbe et al., 2017; Holbrook et al., 1999). Existing prognostic models are largely limited to specific subgroups, such as traumatic brain injury, and often have methodological or validation limitations (Helmrich et al., 2022; Perel et al., 2006). Consequently, validated multivariable prognostic models for long-term patient-reported outcomes (PROMs) in broader trauma populations remain scarce (Salim et al., 2023).

Using a prediction tool at discharge improves patient counselling, supports shared decisions, and aids recovery, influencing many medical fields (Stacey et al., 2024; Vromans et al., 2022). Accurate, personalised outcome predictions enable risk-based follow-up, targeted rehab, and efficient resource use in trauma care (Salim et al., 2023). These tools help clinicians, rehab specialists, and health workers identify early risks of poor outcomes at discharge and support shared decision-making. The present study aimed to develop and internally validate multivariable prediction models to estimate HRQoL, self-rated health, and functional disability at 6 and 12 months following major traumatic injury.

## Patient and methods

### Study Design and Data Source

A retrospective analysis of adult major trauma patients at a Level 1 trauma centre was conducted. Eligible participants (≥18 years, ISS ≥12) survived to hospital discharge. Model development and reporting followed the Transparent Reporting of a Multivariable Prediction Model for Individual Prognosis or Diagnosis + Artificial Intelligence (TRIPOD+AI) guidelines (Collins et al., 2024)

### Study population

The study included adult patients 18+ years admitted with major trauma, defined as an ISS ≥12, who survived to hospital discharge. Patients were excluded if they resided outside Australia, were homeless, lacked contact information, or were unable to communicate in English directly or via a proxy. Follow-up assessments were scheduled at 6 and 12 months post-discharge; individuals who could not be contacted at 6 months remained eligible for the 12-month follow-up. Additional operational details of cohort enrolment and follow-up procedures have been reported previously (Dale et al., 2024).

### Outcomes

The predicted outcomes were HRQoL, self-rated health and functional disability at 6 and 12 months post-discharge. Health-related quality of life HRQoL was assessed using the EuroQol 5-Dimension 5-Level (EQ-5D-5L) descriptive system, with responses converted to utility values using the Australian value set (range −0.301 to 1) (Herdman et al., 2011; Norman et al., 2023). Self-rated health was assessed using the EuroQol visual analogue scale (EQ-VAS), ranging from 0 to 100. Functional disability was assessed using the 12-item World Health Organisation Disability Assessment Schedule 2.0 (WHODAS 2.0) (World Health Organization, 2012). Item responses were modelled with an item response theory graded response model to derive latent disability scores, which were transformed to a 0–100 metric following WHO guidance, with higher scores indicating greater disability (World Health Organization, 2012). After prediction, scores were dichotomised to assess clinical usefulness: poor self-rated health was defined as an EQ-VAS score below 65, approximately one minimally important difference (7–12 points) below the Australian population mean of 73.2 (Pickard et al., 2007; Redwood et al., 2024). Poor functioning as a WHODAS 2.0 score of 25 or higher, corresponding to moderate or greater disability on the ICF severity scale (World Health Organization, 2001).

### Candidate predictors

Candidate predictors were selected based on clinical relevance and evidence from published systematic reviews and meta-analyses (Ferede et al., 2025; Ferede et al., 2026). Because the study used secondary cohort data, predictor selection was further constrained to variables routinely collected in the dataset to ensure methodological transparency and clinical applicability. Predictors routinely available at hospital discharge were used for 6-month models, whereas both discharge-level and 6-month post-discharge variables were considered for 12-month prediction. Predictor domains included sociodemographic characteristics (age, sex, education, marital status, and pre-injury employment), baseline health status (pre-injury EQ-VAS), injury-related factors (ISS, injury type and mechanism, presence of multi-trauma, and injury locations such as the head, face, chest, abdomen, extremities, and external regions), and treatment-related variables (operative intervention, intensive care unit (ICU) admission, hospital length of stay (LOS), and discharge destination). For 12-month models, four additional post-discharge indicators measured at the 6-month follow-up were included: residential status, pain score, EQ-5D-5L utility score, and WHODAS 2.0 functional disability score. Candidate predictors and outcomes are described in Supplementary Table 1.

### Sample Size and Missing Data

Missing predictor values were imputed using missForest, with the outcome variables included in the model (Stekhoven & Bühlmann, 2011). Participants with missing outcome values had their outcomes imputed solely to improve the quality of predictor imputation; these participants were subsequently excluded from model fitting and validation. This approach preserves the benefits of outcome-informed imputation while ensuring model development was based exclusively on participants with observed outcomes. Because an existing dataset was used, a priori sample size calculation was not performed; instead, sample size adequacy was assessed post hoc using the shrinkage factor as a measure of potential overfitting, accounting for the varying number of candidate predictors across model variants (Riley et al., 2019).

### Statistical Analysis and Model Development

Descriptive statistics are presented as mean ± standard deviation (SD) or median [interquartile range (IQR)] for continuous variables, and as counts and percentages for categorical variables. The EQ-5D-5L utility score was modelled using fractional logistic regression, selected after preliminary comparison with beta and linear regression models, based on residual diagnostics and calibration, in line with established methodological guidance (Papke & Wooldridge, 1996). The EQ-VAS and WHODAS 2.0 outcomes were analysed using linear regression, with model assumptions assessed through residual diagnostics and tests for heteroskedasticity (Breusch & Pagan, 1979; Harrell & Levy, 2022). These comprised: (i) a full model retaining continuous predictors on their natural scale; (ii) a grouped elastic net penalised model incorporating coefficient shrinkage and variable selection, with the penalisation parameter α set to 0.5 and lambda selected via 10-fold cross-validation using the one-standard-error criterion; (iii) a multivariable fractional polynomial model allowing flexible functional forms for continuous predictors to capture non-linear associations; and (iv) a categorised model in which continuous predictors were grouped according to prior evidence and clinical interpretability. All analyses were conducted in R (version 4.5.1; R Foundation for Statistical Computing).

### Internal validation and model performance

Model performance was measured across three domains: predictive accuracy, explained variance, and calibration. Predictive accuracy for continuous outcomes (EQ-5D-5L, EQ-VAS, and WHODAS 2.0) was assessed using root mean squared error (RMSE) and mean absolute error (MAE), where lower values indicate better predictive accuracy. Explained variance was measured using the squared Pearson correlation (R^2^). Calibration was assessed using the calibration slope, intercept, and calibration-in-the-large. The slope indicates agreement across predictions; a value of 1 means perfect calibration. The intercept shows systematic deviation on the model’s link scales, while calibration-in-the-large indicates deviations on the outcome scale. Values near zero mean no consistent over- or under-prediction.

Model performance was assessed using non-parametric bootstrap internal validation with 1,000 resamples, applied consistently across all models to enable comparison (Fernandez-Felix et al., 2021). In each bootstrap resample, the full modelling process was repeated, ensuring that optimism estimates reflect the complete modelling process rather than coefficient estimation alone (Harrell & Levy, 2022). Model performance was evaluated in both the bootstrap sample (apparent performance) and the original dataset (test performance). Optimism was estimated as the mean difference between apparent and test performance across all resamples, and optimism-corrected estimates were obtained by applying this penalty to the apparent performance on the full original sample. For metrics where higher values indicate better performance (R^2^, calibration slope), the mean optimism was subtracted from the apparent estimate. For error metrics where lower values indicate better performance (RMSE, MAE), the mean optimism was added to the apparent estimate as a penalty. The calibration intercept and calibration-in-the-large are target-zero metrics and are therefore reported only as apparent values. All performance metrics are reported as both apparent and optimism-corrected values where applicable.

### Model selection and sensitivity analyses

Final model selection prioritised optimism-corrected calibration (the slope closest to 1 and the intercept closest to 0), followed by prediction error, and explained variance. When competing models showed similar performance, preference was given to the most parsimonious model with the highest shrinkage factor and the fewest predictors. Once the final model was selected, pre-specified sensitivity analyses were conducted to evaluate model performance across relevant patient subgroups, including patients who self-reported outcomes, those with major injuries (ISS ≥ 16), surgical patients, ICU-admitted patients, older adults (aged ≥ 65 years), and those without significant head injury. Sensitivity analyses also evaluated robustness to alternative imputation strategies, bootstrap replication numbers, and modelling frameworks.

### Assessment of clinical utility

Decision curve analysis (DCA) evaluated the models’ clinical utility by comparing model-guided treatment referrals with refer-all and refer-none strategies across threshold probabilities. (Vickers & Elkin, 2006; Vickers & Holland, 2021). The clinical decision evaluated was referral to outpatient rehabilitation following discharge based on predicted risk of poor recovery. Poor recovery was defined as EQ-5D-5L utility <0.78, corresponding to one minimum clinically important difference (MCID) below the Australian population norm of 0.86 (McGlothlin & Lewis, 2014; Redwood et al., 2024); EQ-VAS <65, corresponding to approximately one MCID (8 points) below the Australian population mean of 73.2 (Pickard et al., 2007)) (Redwood et al., 2024); WHODAS 2.0 ≥25, based on the International Classification of Functioning, Disability and Health (ICF) (TB Üstün, 2012; World Health Organization, 2012). These thresholds represent poor recovery in the health-related quality of life and disability/function domains.

Predicted probabilities of poor recovery were obtained by regressing the binary poor-recovery indicator on the model linear predictor. Clinical utility was then assessed using decision-curve analysis, comparing the prediction models with treat-all and treat-none strategies across threshold probabilities from 0.01 to 0.99. Net benefit was calculated as follows (Vickers & Elkin, 2006):

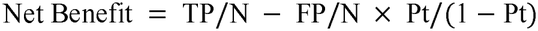

Where TP is the number of true positives, FP is the number of false positives, Pₜ is the threshold probability, and N is the total number of participants evaluated.

Sensitivity analyses evaluated the robustness of net benefit to alternative definitions of poor recovery by repeating the decision-curve analysis using different cut-points for each outcome. For EQ-5D-5L utility, alternative cut-points of 0.70 (approximately two MCIDs below the Australian population norm), 0.86 (Australian population norm), 0.90 (near-perfect health), and 1.00 (perfect health) were evaluated (Redwood et al., 2024) (Norman et al., 2023). For EQ-VAS, alternative cut-points of 73 (Australian population mean) and 90 (near-perfect health) were evaluated (Redwood et al., 2024). For WHODAS 2.0, an alternative cut-point of ≥50 (severe disability) was evaluated (World Health Organization, 2012). For ease of clinical interpretation, net benefit was additionally expressed per 100 patients.

### Model presentation

The final selected models were converted into clinician-oriented nomograms and integrated into a web-based application developed using the Shiny framework in R, to facilitate individualised outcome estimation at the point of discharge. No model updating was performed, as the current study focused on model development and internal validation.

## Results

### Participant characteristics

Of 508 participants enrolled at discharge, 413 (81.3%) provided outcome data at 6 months and 383 (75.4%) at 12 months; 436 (85.8%) provided data at one or both time points, and 72 (14.2%) at neither (Figure 1). At baseline, the mean age was 50 years; 26% were female; 40% were admitted to the ICU; the median hospital stay was 7 days; 75% were discharged home (Table 1). Participants who were not followed were younger and more often injured through violence or self-harm (12.5% vs 7.1%), but less often had multi-trauma (16.7% vs 27.5%) or serious abdominal injury and had shorter hospital stays (Supplementary Table 2).

**Figure 1:**
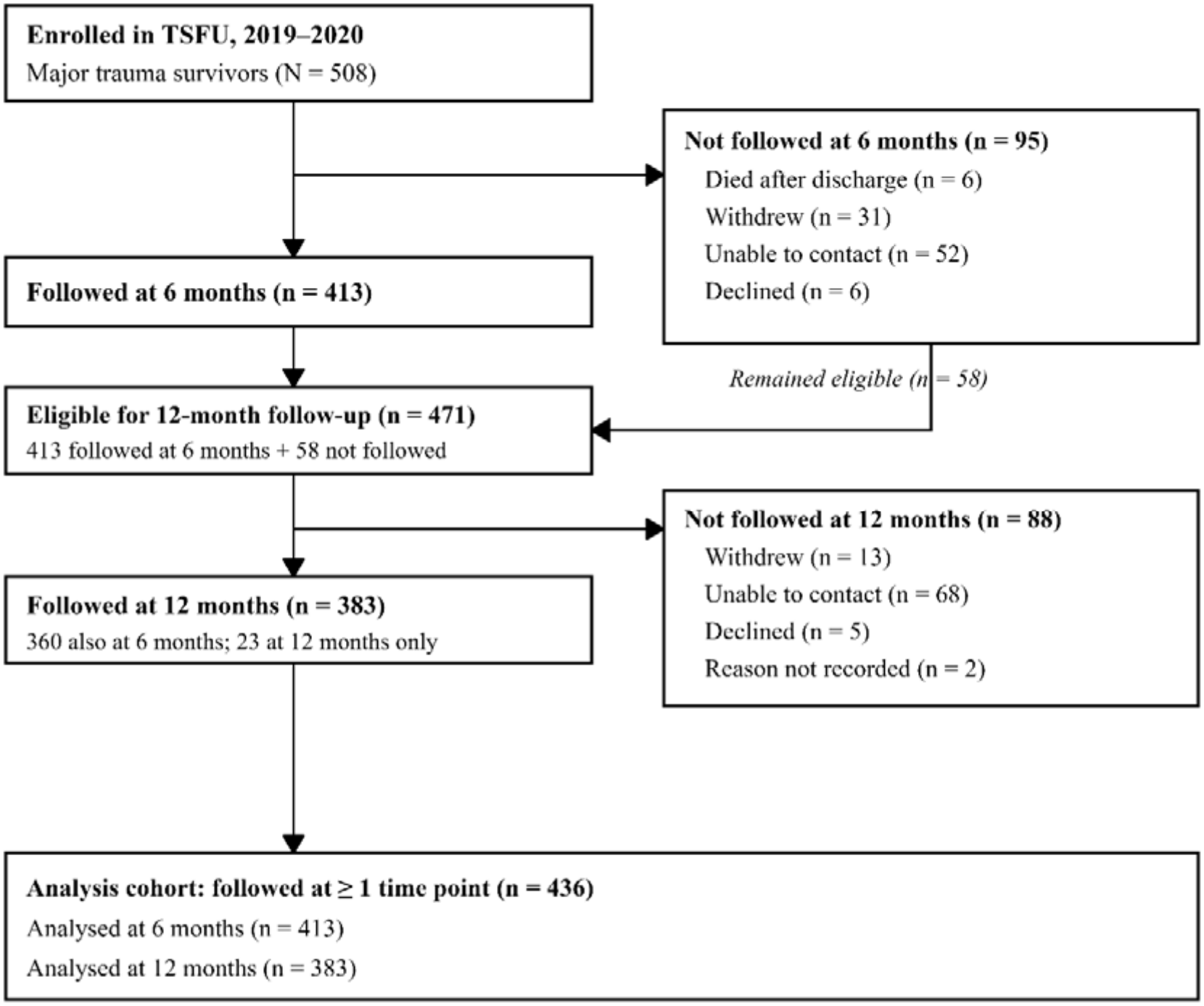
PRISMA Flow of participants through 6- and 12-month follow-up in the Trauma Survivors Follow-Up (TSFU) study

**Table 1:** Participant characteristics at baseline and follow-up.

| **Variable** | **Baseline<br>(N = 508)** | **6-month<br>(N = 413)** | **12-month<br>(N = 383)** |
|---|---|---|---|
| **Demographics** |  |  |  |
| Female sex | 132 (26.0) | 104 (25.2) | 99 (25.8) |
| Age (years)<sup>a</sup> | 49.9±19.7 | 50.7 ± 19.6 | 50.7 ± 19.8 |
| Education, n (%) |  |  |  |
| *Primary* | 31 (6.1) | 30 (7.3) | 26 (6.8) |
| *Secondary* | 317 (62.4) | 242 (58.6) | 225 (58.7) |
| *Tertiary* | 160 (31.5) | 141 (34.1) | 132 (34.5) |
| Relationship status, n (%) |  |  |  |
| *Married/de facto* | 259 (51.0) | 219 (53.0) | 200 (52.2) |
| *Never married* | 149 (29.3) | 100 (24.2) | 97 (25.3) |
| *Partnered, not living together* | 21 (4.1) | 21 (5.1) | 18 (4.7) |
| *Previously married* | 79 (15.6) | 73 (17.7) | 68 (17.8) |
| Pre-injury working, n (%) | 326 (64.2) | 259 (62.7) | 241 (62.9) |
| Pre-injury EQ-VAS (0–100)<sup>b, c</sup> | 87 (80-95) | 90 (80–99) | 90 (80–100) |
| **Injury characteristics** |  |  |  |
| ISS<sup>b</sup> | 17 (14-22) | 17 (14–22) | 17 (14–22) |
| Injury type, n (%) |  |  |  |
| *Blunt* | 487 (95.9) | 399 (96.6) | 371 (96.9) |
| *Non-blunt* | 21 (4.1) | 14 (3.4) | 12 (3.1) |
| Injury mechanism, n (%) |  |  |  |
| *Falls* | 155 (30.5) | 128 (31.0) | 118 (30.8) |
| *Transport* | 275 (54.1) | 222 (53.8) | 213 (55.6) |
| *Violence/self-harm* | 40 (7.9) | 29 (7.0) | 20 (5.2) |
| *Other/Unknown* | 38 (7.5) | 34 (8.2) | 32 (8.4) |
| Injury to body region (AIS ≥3), n (%) |  |  |  |
| *Abdomen* | 92 (18.1) | 79 (19.1) | 72 (18.8) |
| *Chest* | 285 (56.1) | 234 (56.7) | 212 (55.4) |
| *Extremities* | 105 (20.7) | 88 (21.3) | 86 (22.5) |
| *Face* | 19 (3.7) | 13 (3.1) | 13 (3.4) |
| *Head* | 149 (29.3) | 120 (29.1) | 114 (29.8) |
| Multi-trauma, n (%) | 129 (25.5) | 111 (27.1) | 102 (26.8) |
| **Clinical characteristics** |  |  |  |
| Operative treatment, n (%) | 146 (28.7) | 120 (29.1) | 118 (30.8) |
| ICU admission, n (%) | 202 (39.8) | 165 (40.0) | 158 (41.3) |
| Mechanical ventilation, n (%) | 103 (20.3) | 85 (20.6) | 80 (20.9) |
| Hospital length of stay (days)<sup>b</sup> | 7.0[3.9,12.8] | 7.1 (4.0,12.9) | 7.6 (4.4, 13.5) |
| Discharge destination, n (%) |  |  |  |
| *Discharge to home* | 383 (75.4) | 307 (74.3) | 284 (74.2) |
| *Rehabilitation* | 50 (9.8) | 42 (10.2) | 41 (10.7) |
| *Others* | 62 (12.2) | 64 (15.5) | 58 (15.1) |
| **Follow-up characteristics** |  |  |  |
| Residential status, n (%) |  |  |  |
| *Home without additional care* |  | 327 (79.2) | 312 (81.5) |
| *Home with additional care* |  | 51 (12.3) | 49 (12.8) |
| *Rehab/hospital* |  | 27 (6.5) | 17 (4.4) |
| *Others* |  | 8 (1.9) | 5 (1.3) |
| EQ-5D-5L utility (0–1)<sup>b, c</sup> |  | 0.898(0.650–0.961) | 0.936 (0.786–0.975) |
| EQ-VAS (0–100)<sup>b, c</sup> |  | 75.0 (50.0–88.0) | 78.5 (60.0–90.0) |
| WHODAS 2.0 score (0–100)<sup>b, d</sup> |  | 51.9 (19.3–77.0) | 46.8 (13.6–78.4) |
| Pain score (0–10)<sup>b, d</sup> |  | 2.0 (0.0–5.0) | 2.0 (0.0–5.0) |

Abbreviations: EQ-5D-5L, EuroQol five-dimension five-level questionnaire; WHODAS 2.0, World Health Organisation Disability Assessment Schedule 2.0.
Values are n (%) unless otherwise stated; a mean ± SD; b median (IQR). c Higher scores indicate better outcomes; d higher scores indicate worse outcomes. Pre-injury EQ-VAS was assessed retrospectively at follow-up using recall. AIS, Abbreviated Injury Scale; EQ-VAS, EuroQol Visual Analogue Scale; ICU, Intensive Care Unit; ISS, Injury Severity Score. Multi-trauma was defined as ≥2 body regions with AIS ≥3.

Participant characteristics were similar across the baseline, 6-month and 12-month samples (Table 1). Outcomes were more favourable at 12 months than at 6 months: median EQ-5D-5L utility was 0.936 vs 0.898, median EQ-VAS 78.5 vs 75.0, and median WHODAS 2.0 score 46.8 vs 51.9 (lower WHODAS 2.0 scores indicate less disability). Using the ICF severity categories as a reference, the median WHODAS 2.0 score fell in the severe range at 6 months and the moderate range at 12 months, indicating gradual improvements over time. Recovery varied widely, with WHODAS 2.0 scores at 12 months ranging from 13.6 (mild) to 78.4 (severe) across the middle half of participants.

### Model predicting HRQoL

Predicted HRQoL at 6 months had a bootstrap test mean RMSE of 0.22-0.23 and MAE of 0.17-0.18 across model variants (Figure 2). The optimism in prediction error was small relative to the minimal clinically important difference in the outcome. Differences between models were more evident in calibration than in prediction error. The elastic-net showed optimism, corrected calibration slopes closer to one (0.85; 95% confidence interval (CI): 0.70–1.02), and smaller intercept deviations (0.18), with an optimism-corrected RMSE of 0.23 and MAE of 0.17, explaining 16.1% of variance after correction (apparent R^2^ = 0.24; optimism = 0.08). The fractional-polynomial and categorised models showed the highest optimism in calibration (corrected slopes 0.733 and 0.725, respectively). Calibration-in-the-large was negligible across all models.

**Figure 2:**
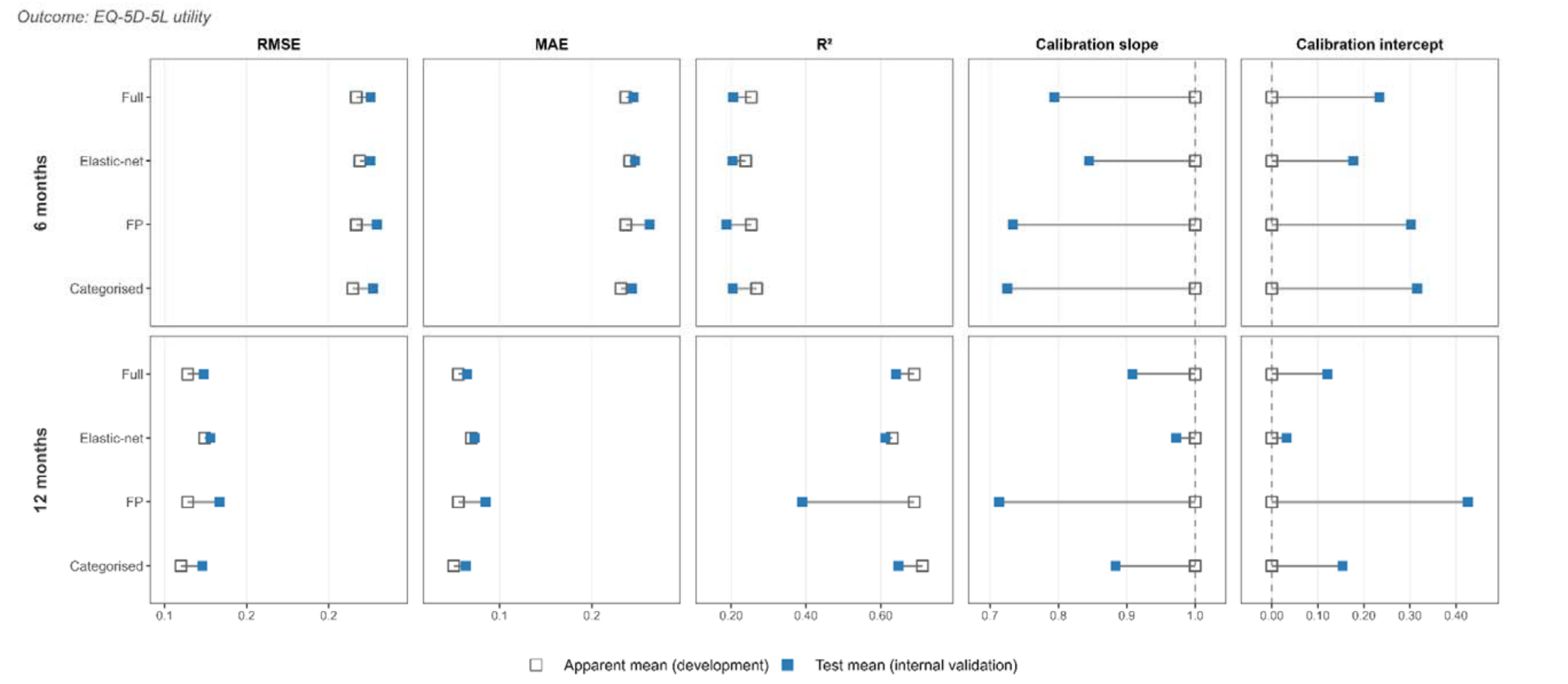
Internal validation performance of prediction models for EQ-5D-5L utility at 6 and 12 months post-discharge. Outcome score (0-1; higher = better quality of life). Dashed reference lines for calibration indicate ideal calibration (calibration slope = 1.0; calibration intercept = 0). RMSE = root mean squared error; MAE = mean absolute error; R² = R-squared.

At 12 months, prediction error decreased (bootstrap test mean RMSE 0.12–0.13; MAE 0.08–0.09), and optimism remained small across all models (Figure 2). Optimism-corrected explained variance (corrected R2 = 0.595), RMSE (0.13), and MAE (0.09) showed substantial improvement for the elastic net when early post-discharge factors were incorporated as predictors. Calibration was strongest for the elastic net (corrected slope: 0.97; intercept: 0.03), indicating good calibration. The fractional-polynomial and the categorised models showed the lowest calibration (slopes 0.71 and 0.88, respectively). Calibration-in-the-large remained negligible at both time points. Across both time points, the full model had similar prediction error and explained variance as the elastic net model but consistently showed lower calibration, slope, and intercept.

### Model predicting self-rated health score

Models predicting self-rated health showed similar predictive accuracy across variants, with bootstrap test mean RMSE ranging from 19.5 to 20.8 and MAE of 15.2 to 16.2 (Figure 3). The optimism in prediction error was small and remained below half the minimal clinically important difference. The elastic net showed calibration slopes closest to 1 (0.91; 95% CI: 0.78–1.08) and the smallest intercept deviation (6.28), with an optimism-corrected RMSE of 20.6 and an MAE of 15.7. It explained 22.2% of variance after correction (apparent R^2^ = 0.28; optimism = 0.06). At 12 months, prediction error decreased (bootstrap test mean RMSE 15.7–17.0; MAE 12.1–13.2), and optimism remained small across all models. The elastic net demonstrated improved explained variance (corrected R^2^ = 0.42), with an optimism-corrected RMSE of 17.4 and an MAE of 13.2. Calibration was strongest for the elastic net (corrected slope 0.96; intercept 2.79). Calibration-in-the-large was negligible at both time points.

**Figure 3:**
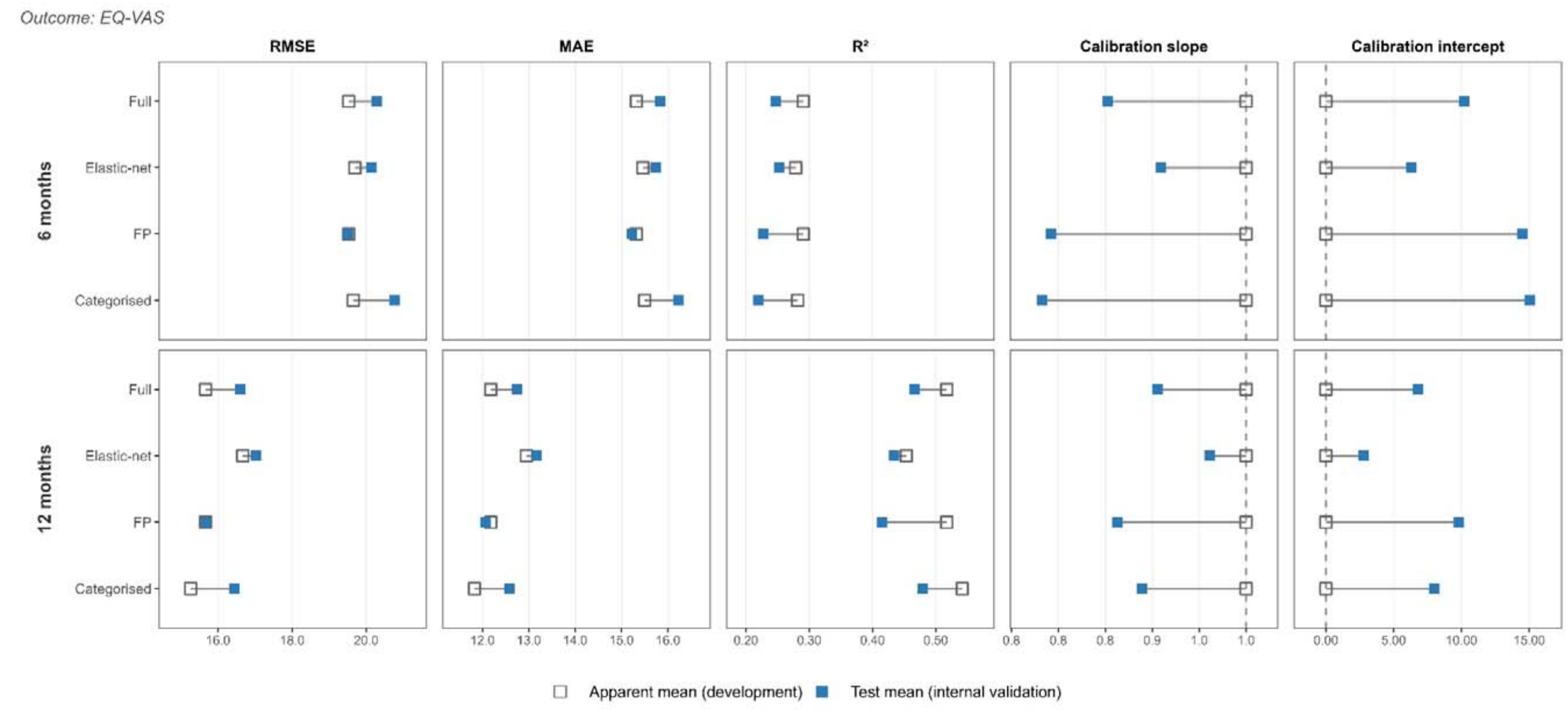
Internal validation performance of prediction models for self-rated health at 6 and 12 months post-discharge. EQ-VAS score (0-100; higher scores indicate better self-reported health status). Dashed reference lines for calibration indicate ideal calibration (calibration slope = 1.0; calibration intercept = 0). RMSE = root mean squared error; MAE = mean absolute error; R² = R-squared.

### Model predicting disability and functional outcome

Across disability and functioning models, internally validated predictive accuracy at 6 months ranged from 26.8 to 27.3 for RMSE and from 22.7 to 22.9 for MAE (Figure 4), with small optimism in prediction error. The elastic net showed calibration slopes closest to 1 (0.89; 95% CI: 0.77–1.03) and the smallest intercept deviation (5.62), with an optimism-corrected RMSE of 27.4 and MAE of 22.9, explaining 18.3% of variance after correction (apparent R^2^ = 0.24; optimism = 0.06).

**Figure 4:**
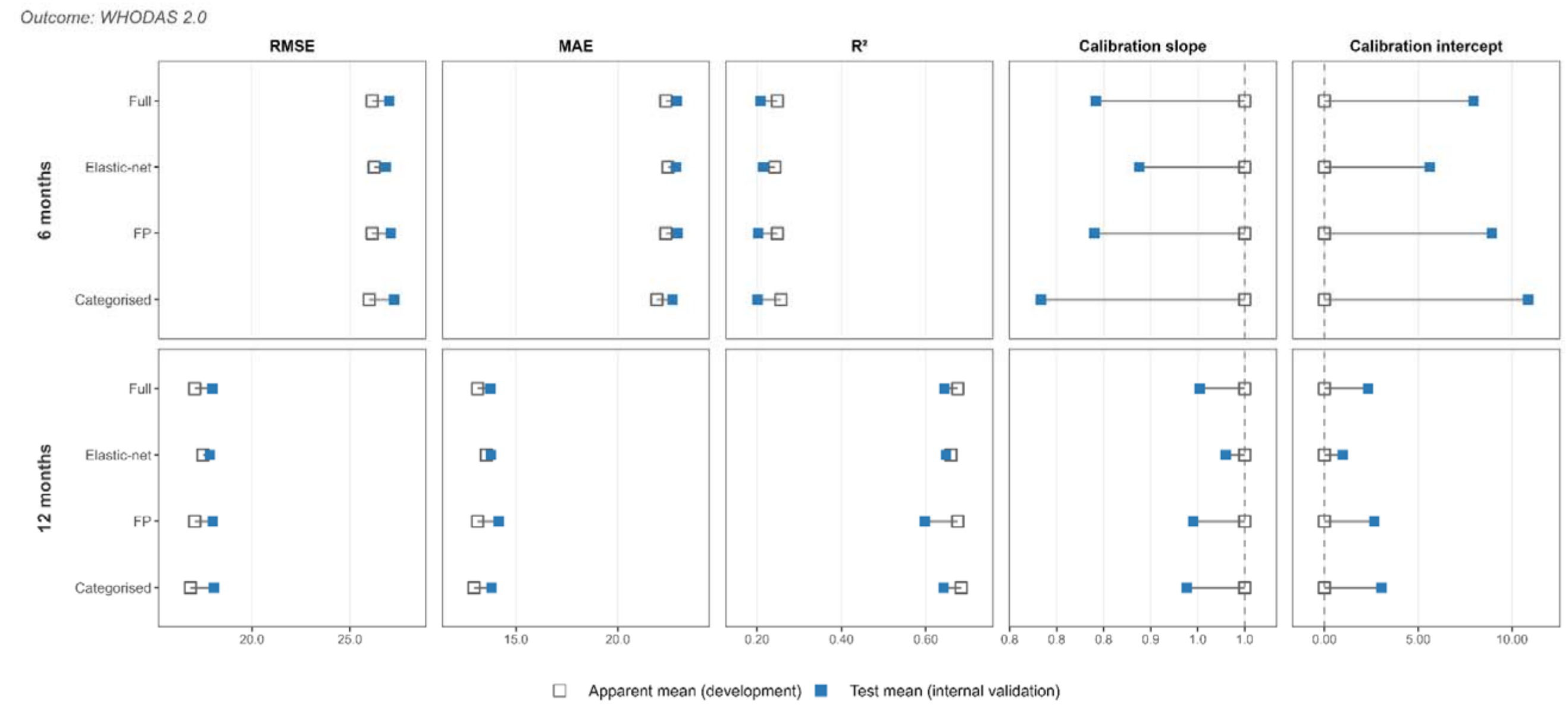
Internal validation performance of prediction models for WHODAS 2.0 at 6 and 12 months post-discharge. Outcome score (0-100; higher = greater disability). Dashed reference lines for calibration indicate ideal calibration (calibration slope = 1.0; calibration intercept = 0). RMSE = root mean squared error; MAE = mean absolute error; R² = R-squared.

At 12 months, predictive accuracy improved (bootstrap test mean RMSE 17.9–18.1; MAE 13.7–13.8), reflecting the inclusion of 6-month outcomes as predictors. Optimism remained small across all models (Figure 4). The elastic net model showed the lowest optimism across all measured performance metrics, with an optimism-corrected RMSE of 18.2, an MAE of 13.8, and an explained variance of 63.7% (2.3% corrected for optimism). Calibration was also strongest for the elastic net (corrected slope 0.98; 95% CI: 0.93–1.04; intercept 0.98). The full model exhibited comparable prediction error and explained variance to the elastic net model but had lower calibration at both time points.

### Final model selection

Penalised elastic net model specifications were selected for all outcomes and time points based on optimism-corrected RMSE, MAE, R^2^, calibration slope, calibration intercept, and parsimony. The selected model also showed minimal overfitting, with the shrinkage factor close to 1 (Supplementary Figure 1). Common predischarge predictors included sex, education, marital status, injury type, extremity-optimism-corrected injury severity, LOS, ICU admission, and discharge destination (Figure 5). Where follow-up data were available, common post-discharge predictors included pain, 6-month functional disability, and non-independent residential status, highlighting the prognostic importance of early recovery. Model coefficients (95%CI) are provided in the Supplementary Table 3. Selected model performance was stable, with sensitivity analyses showing only minor variation in performance metrics across subgroups and complete-case analyses (Supplementary Table 4). The final selected models were implemented in a web-based calculator to facilitate individualised prognostic estimation at the point of discharge, accessible at: https://aushsi.shinyapps.io/TraumaOutcomesPredictor/.

**Figure 5:**
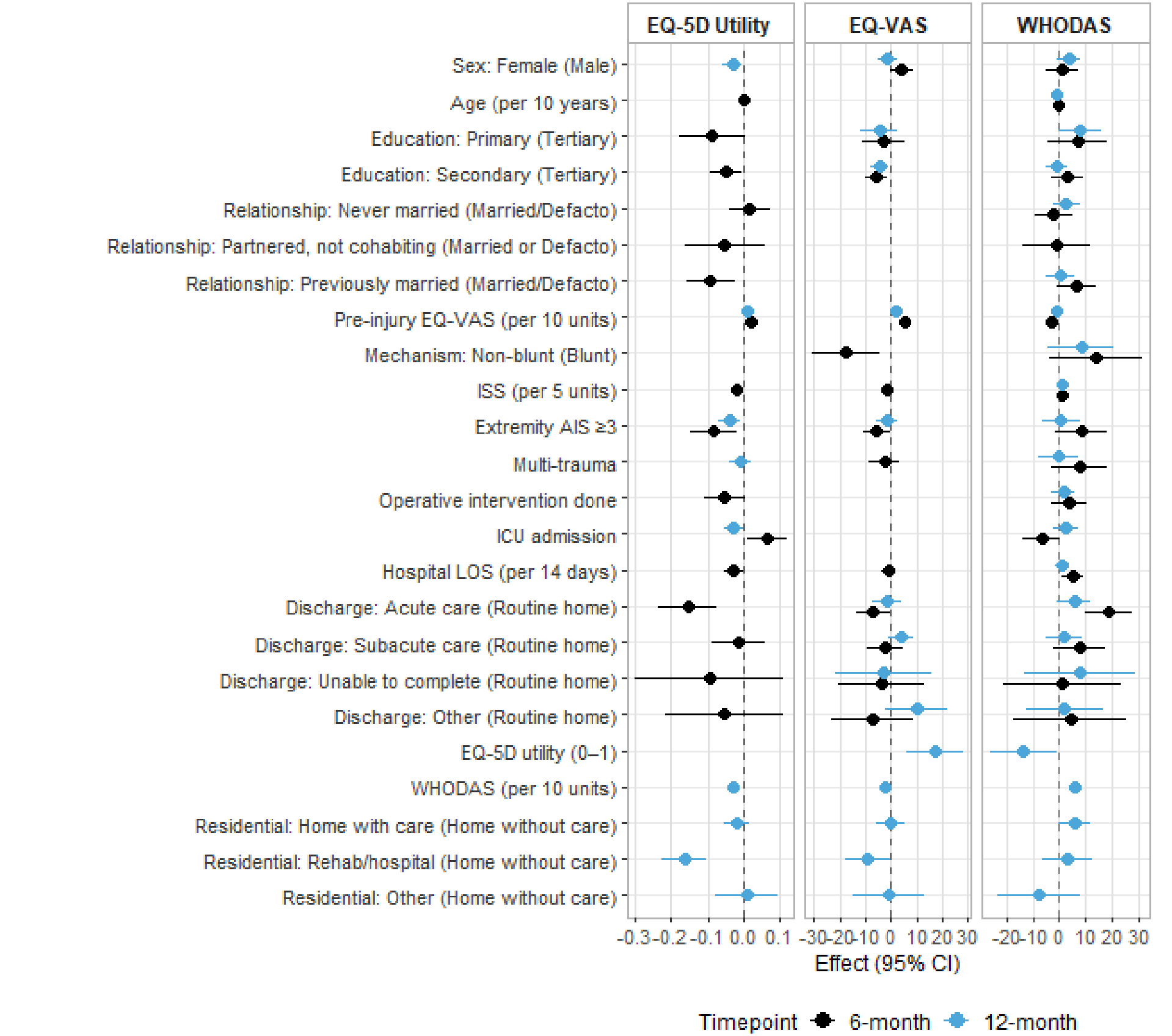
Average marginal effects of predictors on 6- and 12-month HRQoL and disability outcomes. Average marginal effects represent the average change in the predicted outcome associated with a one-unit increase in a continuous predictor or a change from the reference category for a categorical predictor. Positive marginal effects indicate better HRQoL, and negative effects indicate poorer HRQoL. For disability, positive marginal effects indicate greater disability, and negative effects indicate less disability. Error bars represent 95% confidence intervals. The dashed line at zero indicates no marginal effect.

### Clinical utility of selected models

The HRQoL models provided greater net benefit than treat-all and treat-none strategies across a range of clinically relevant threshold probabilities at the primary outcome cut-point (<0.78) at both 6 and 12 months (Figure 6). Net benefit remained positive across most evaluated threshold probabilities. Sensitivity analyses using alternative cut-points (0.70–1.00) demonstrated variation in incremental net benefit according to the definition of poor recovery. As the outcome cut-point approached perfect health (1.00), the models provided more limited incremental net benefit over the treat-all strategy, particularly at lower threshold probabilities (Figure 7).

**Figure 6:**
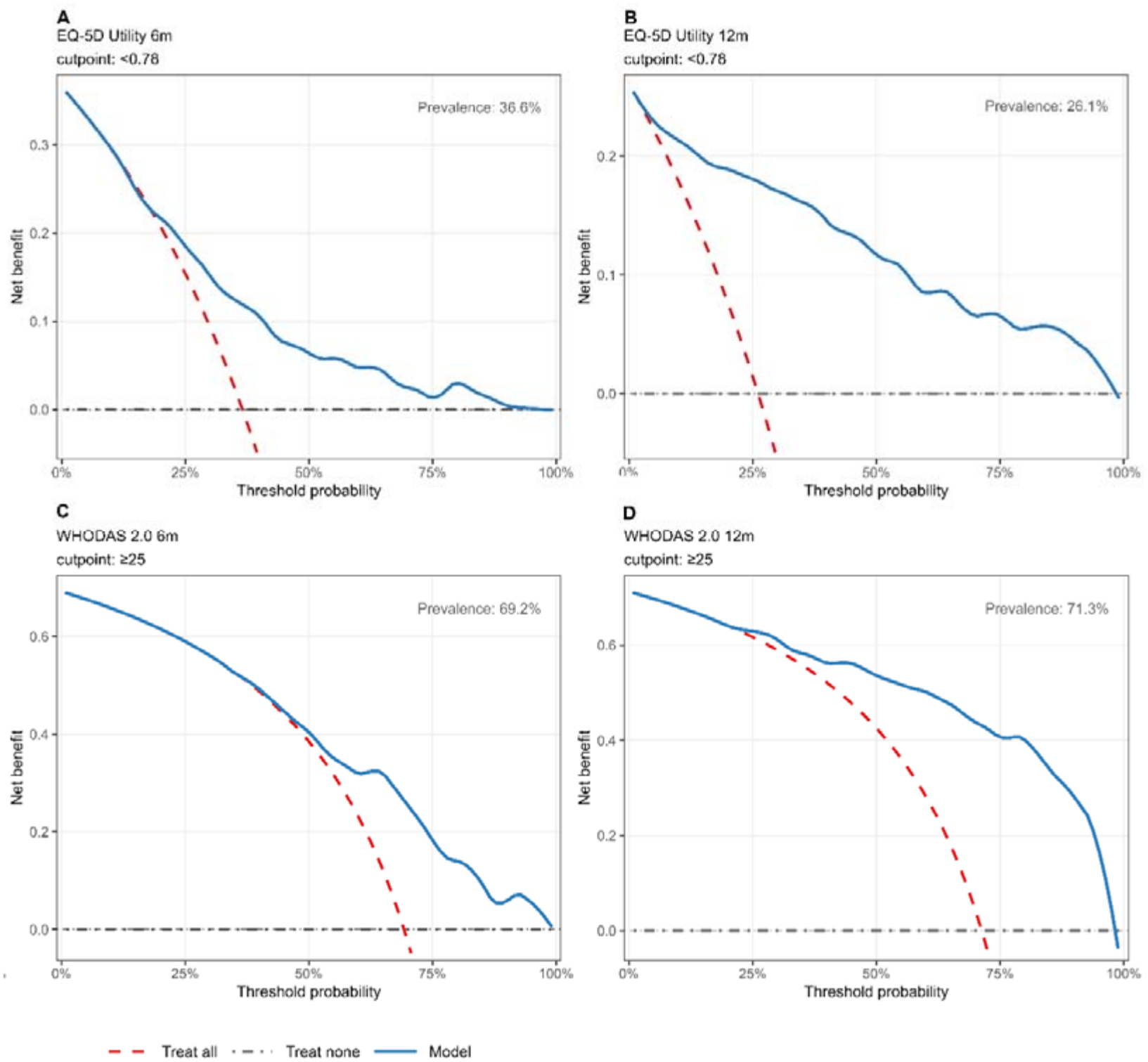
Decision curve analysis for prediction models at 6 and 12 months post-discharge Each panel shows net benefit across threshold probabilities at a predefined cut point for poor outcome: EQ-5D-5L utility score <0.78 (panels A–B) and WHODAS 2.0 ≥25 (panels C–D), at 6 months (A and C) and 12 months (B and D). Prevalence noted in each panel. Cut points based on minimal clinically important differences and norms.

**Figure 7.**
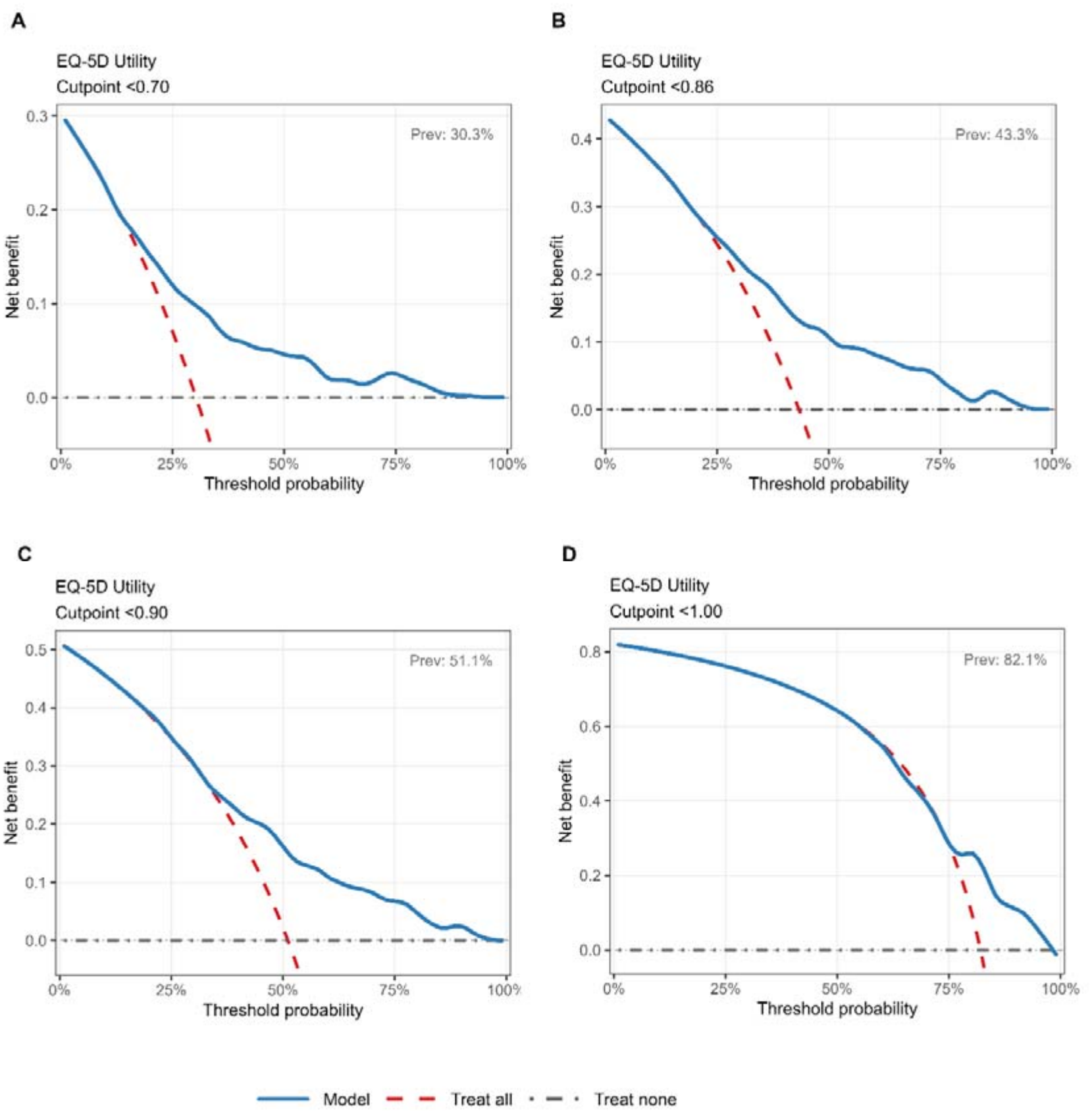
Sensitivity analysis of decision curve analysis cut points for EQ-5D-5L utility score at 6 months post-discharge. Each panel shows net benefit across threshold probabilities for various cut points defining poor health-related quality of life: <0.70 (A), <0.86 (B), <0.90 (C), and <1.00 (D).

For EQ-VAS, at the primary cut-point of <65, the models demonstrated greater net benefit than the alternative strategies across a range of threshold probabilities. Sensitivity analyses using cut-points of <73 and <90 demonstrated clinical utility across alternative definitions of poor recovery (Supplementary Figure 2). For WHODAS 2.0, at the primary cut-point of ≥25, the models demonstrated greater net benefit than the treat-all and treat-none strategies across a range of threshold probabilities, with more pronounced incremental net benefit at 12 months (Figure 6). At the stricter cut-point of ≥50, the models continued to demonstrate net benefit over the default strategies across a range of threshold probabilities at both time points, supporting their potential clinical utility across varying levels of disability severity (Supplementary Figure 3).

## Discussion

This study developed and internally validated multivariable prediction models for long-term HRQoL, self-rated health and functional disability after major trauma. The models demonstrated moderate predictive performance at 6 months and stronger performance at 12 months, with generally acceptable calibration. Differences in predictive accuracy between modelling strategies were small, although the more parsimonious penalised models provided relatively consistent calibration. Decision curve analysis suggested potential net benefit over treat-all and treat-none strategies across selected decision thresholds. Important predictors included baseline health, sociodemographic characteristics, injury-related factors and hospital care variables, with recovery information collected at 6 months contributing to predictions of 12-month outcomes.

The observed predictive performance is broadly consistent with previous trauma studies predicting long-term functional recovery and neurological outcomes following traumatic brain injury (TBI)(Al Tannir et al., 2024; de Graaf et al., 2019; Helmrich et al., 2022). For example, de Graaf et al. (2019);developed a model predicting functional recovery at 12 months using clinical characteristics and functional status measured at 6 weeks, reporting an optimism-corrected R^2^ of 0.28 and an AUC of 0.77. Although direct comparisons are limited by methodological differences, these findings support the potential to predict long-term recovery after trauma with meaningful yet imperfect accuracy. The remaining uncertainty may partly reflect the complex and evolving nature of recovery, while the observed net benefit suggests that even moderately accurate models may offer decision-making value at selected thresholds (Van Calster et al., 2018). Calibration varied more across modelling strategies than explained variance or prediction error, with elastic-net regression providing relatively consistent performance. These findings favour parsimonious modelling while acknowledging uncertainty in individual predictions (Oeyen et al., 2018; Steyerberg, 2019).

The stronger performance of the 12-month models incorporating 6-month recovery measures highlights the potential value of combining baseline characteristics with early recovery information. These measures may capture prognostic factors not available at discharge, potentially explaining some of the uncertainty in early predictions. In contrast, the modest performance of the 6-month models may partly reflect the limited prognostic information captured by routine trauma registries and the complex, evolving nature of recovery after major trauma. The importance of individual prognostic factors also differed across outcomes and time points. Predictors available at discharge explained only part of the variation in 6-month outcomes, consistent with previous research (de Graaf et al., 2019; Halicka et al., 2023; Helmrich et al., 2022). By 12 months, recovery-related factors, particularly 6-month PROMs and residential status, became more influential, suggesting that early recovery indicators captured some of the uncertainty not explained by discharge predictors and highlighting the dynamic nature of recovery. These findings highlight the potential value of incorporating longitudinal recovery information into prognostic assessment, consistent with previous research demonstrating the prognostic relevance of early functional status and the dynamic nature of recovery (de Graaf et al., 2019; Enting et al., 2024). Predictor importance also varied across outcomes. Injury severity was more influential in predicting disability, whereas psychosocial factors, including relationship status, contributed more strongly to HRQoL prediction, consistent with previous research highlighting the multidimensional nature of recovery (Abedzadeh-Kalahroudi et al., 2015; de Graaf et al., 2019; Helmrich et al., 2022).

From a clinical perspective, DCA suggested that selected models could provide greater net benefit than treating all or no patients across a range of threshold probabilities. Similar findings have been reported for a nomogram-based prediction model for traumatic brain injury outcomes (Yuan et al., 2025). However, the magnitude of net benefit varied with the definition of poor recovery. As the outcome cut-point increased towards perfect health, the prevalence of poor recovery increased, shifting the point at which the model outperformed the treat-all strategy towards higher threshold probabilities. This is consistent with decision curve analysis theory, as higher outcome prevalence generally favours the treat-all strategy over a wider threshold range (Arredondo Montero, 2025; Vickers & Elkin, 2006). The findings suggest that potential clinical utility depends on both the outcome definition and the decision threshold. Lower decision thresholds identify more patients for additional support, potentially increasing intervention costs, whereas higher thresholds select fewer patients but increase the risk of missing those who could benefit. Selecting appropriate thresholds, therefore, requires consideration of clinical priorities, resource availability, and the balance between potential benefits and costs.

An important clinical implication is the potential to move from non-stratified post-discharge care to risk-based care. Using routinely collected information available at discharge, the models could help identify patients at greater risk of poor long-term recovery and inform follow-up and rehabilitation planning. The web-based risk calculator illustrates how these predictions could be made accessible to clinicians, potentially supporting early risk stratification, shared decision-making and communication about expected recovery. As additional information becomes available, reassessment could further refine prognostic estimates and care planning. At the health-system level, this approach could help prioritise limited follow-up resources and inform communication with compensation and insurance stakeholders. However, given the models’ moderate predictive accuracy and the absence of clinical implementation testing, they should complement rather than replace clinical judgement, and their effects on patient outcomes and resource use remain to be established.

Several limitations should be considered when interpreting the findings. First, the models were developed using data from a single trauma centre and underwent only internal validation, limiting their generalisability to other populations and healthcare systems. Second, potentially important pre-injury health, psychosocial and socioeconomic factors were not fully captured, which may have contributed to unexplained variation in long-term outcomes. Third, reliance on PROMs may introduce measurement and reporting biases, while differential follow-up participation could affect cohort representativeness. Finally, although the models addressed multiple PROMs, they did not capture all dimensions of recovery, limiting the comprehensiveness of prognostic assessment.

Despite these limitations, the study has important strengths, including prospectively collected trauma-registry data, modelling multiple PROMs as continuous measures, bootstrap-based internal validation, direct comparison of modelling strategies, assessment of potential clinical utility across multiple decision thresholds, and extensive sensitivity analyses to evaluate the robustness of findings. The emphasis on calibration and model parsimony further provides a foundation for external validation and future clinical application.

Future research should prioritise external validation across diverse trauma populations and healthcare systems, followed by model updating where necessary. Developing dynamic prognostic frameworks that incorporate longitudinal post-discharge information could further improve predictive accuracy by updating initial estimates as recovery progresses. Expanding predictor domains beyond routine registry variables to include readily obtainable psychological, socioeconomic and biological factors may help explain some of the remaining variation in long-term patient-reported outcomes. Extending prediction models to additional outcomes, including return to work, pain and healthcare costs, could provide a more comprehensive assessment of the functional and economic consequences of major trauma. Economic evaluations should assess the potential cost-effectiveness of model-guided follow-up and rehabilitation strategies. Finally, prospective studies should examine whether integrating model predictions into clinical pathways improves decision-making, patient outcomes and resource allocation.

## 5.1 Conclusion

Long-term recovery outcomes following major trauma could be predicted with moderate accuracy and good calibration using routinely collected pre-discharge and recovery-phase information. While discharge-available predictors provided meaningful prognostic information at 6 months, incorporating 6-month recovery status improved prediction at 12 months, highlighting the dynamic nature of recovery. Predictor importance varied across outcomes, reflecting the contributions of injury-related and psychosocial factors. Together, these findings provide a foundation for more individualised prognostic assessment, risk stratification and targeted follow-up after major trauma. Further external validation, economic evaluation and prospective assessment of clinical impact are needed before routine implementation.

## Data Availability

The data supporting the findings of this study are not publicly available due to ethical restrictions governing the use and sharing of patient-level data.

## Authors contribution

**ZF:** Writing, original draft, review & editing, Visualisation, Software, Methodology, Investigation, Analysis, Conceptualisation. **EW:** Writing, Review & Editing, Resources, Methodology, Investigation, Data Curation. **KD:** Writing, review & editing, Visualisation, Resources, Methodology, Investigation. **MW:** Writing, Review & Editing, Visualisation, Supervision, Resources, Methodology, Data Curation, Conceptualisation. **BS:** Writing, review & editing, Visualisation, Supervision, Resources, Methodology, Investigation, Analysis, Conceptualisation. **MS:** Writing, review & editing, Supervision, Resources, Methodology, Investigation, Data curation, Conceptualisation. **SMC:** Writing, Review & Editing, Visualisation, Supervision, Resources, Methodology, Investigation, Conceptualisation.

## Ethics statement

Ethics approval was obtained from the Gold Coast Hospital and Health Service Human Research Ethics Committee (HREC reference: HREC/2024/QGC/104621), with site-specific authorisation (SSA/2024/QGC/104621). As this study used de-identified secondary cohort data, individual patient consent was waived in accordance with the approved ethics protocol

## Acknowledgements

The authors thank the Trauma Service at Gold Coast University Hospital for providing access to the trauma cohort data used in this study. The authors also acknowledge Dr Silvia Manzanero of the Jamieson Trauma Institute for facilitating access to the data and the ethics approval process. The authors further thank Jacelle Warren and Clifford Afoakwah for their statistical input and advice.

## List of Abbreviations

CI: Confidence interval
DCA: Decision curve analysis
EQ-5D-5L: EuroQol five-dimensional, five-level questionnaire
EQ-VAS: EuroQol visual analogue scale
HRQoL: Health-related quality of life
ICF: International Classification of Functioning, Disability and Health
ICU: Intensive care unit
IQR: Interquartile range
ISS: Injury Severity Score
LOS: Length of stay
MCID: Minimum clinically important difference
PROMs: Patient-reported outcome measures
RMSE: Root mean squared error
TBI: Traumatic brain injury
TRIPOD: Transparent Reporting of a Multivariable Prediction Model for Individual Prognosis or Diagnosis
TRIPOD+AI: Transparent Reporting of a Multivariable Prediction Model for Individual Prognosis or Diagnosis + Artificial Intelligence
WHODAS 2.0: World Health Organization Disability Assessment Schedule 2.0

---

**Supplementary Table 1:** Definitions of outcomes and candidate predictors.

| **Variable** | **Definition and categories** |
|---|---|
| **Outcome variables<br>(measured at 6- and 12-month follow-up)** |  |
| EQ-5D-5L utility | Five EQ-5D domains scored using the Australian value set (−0.301 to 1; higher = better health), rescaled to 0–1 for fractional logistic regression |
| WHODAS 2.0 | Twelve items scored using a graded response model and transformed to a 0–100 scale (higher = greater disability) |
| EQ-VAS | Self-rated health from 0 (worst) to 100 (best) |
| Non-return to work | Not returned to any paid employment at follow-up (Yes/No), among participants employed before injury |
| **Candidate predictors: Sociodemographic and pre-injury characteristics<br>(trauma registry and retrospective follow-up interviews)** |  |
| Sex | Male; female |
| Age | Years at injury |
| Education | Highest educational attainment: primary; secondary; tertiary (classified according to Australian Standard Classification of Education [ASCED]) |
| Relationship status | Married/de facto; partnered, not living together; never married; previously married (divorced, separated or widowed) |
| Working before injury | Yes (full- or part-time); no |
| Pre-injury EQ-VAS | Pre-injury health rated on a 0-100 scale |
| **Candidate predictors: Injury characteristics<br>(trauma registry)** |  |
| Injury Severity Score | Anatomical injury severity (1–75); higher scores indicate more severe injuries |
| Injury type | Broad injury classification: blunt or non-blunt trauma |
| Injury mechanism | Primary mechanism of injury categorised using ICD-10 external-cause codes: transport, fall, violence/self-harm, or other |
| Serious injury by body region | Presence of serious injury (AIS ≥3) in the head, face, chest, abdomen, extremities, or external body region (Yes/No for each region) |
| Multi-trauma | Serious injuries (AIS ≥3) affecting two or more body regions |
| **Candidate predictors: Acute care and discharge characteristics<br>(trauma registry)** |  |
| Operative intervention | One or more operative procedures during the index admission, classified using ACHI procedure codes |
| ICU admission | Admission to an intensive care unit during the index admission (Yes/No) |
| Hospital length of stay | Number of days from hospital admission to discharge |
| Discharge destination | Location after discharge: home, rehabilitation, or other (acute hospital transfer or incomplete treatment) |
| **Candidate predictors: Six-month recovery status<br>(12-month models only)** |  |
| Residential status | Living arrangement at follow-up: home without care, home with care, rehabilitation or hospital, or other |
| Pain | Self-reported pain intensity on a 0–10 numerical rating scale |
| EQ-5D-5L utility and WHODAS 2.0 | Health-related quality of life and disability measures, as defined above |
| Proxy respondent | Follow-up interview completed by a proxy respondent rather than the participant (Yes/No) |

AIS, Abbreviated Injury Scale; ACHI, Australian Classification of Health Interventions; EQ-VAS, EuroQol visual analogue scale; ICD-10, International Classification of Diseases, 10th Revision; ICU, intensive care unit; WHODAS, World Health Organisation Disability Assessment Schedule.

**Supplementary Table 2:**
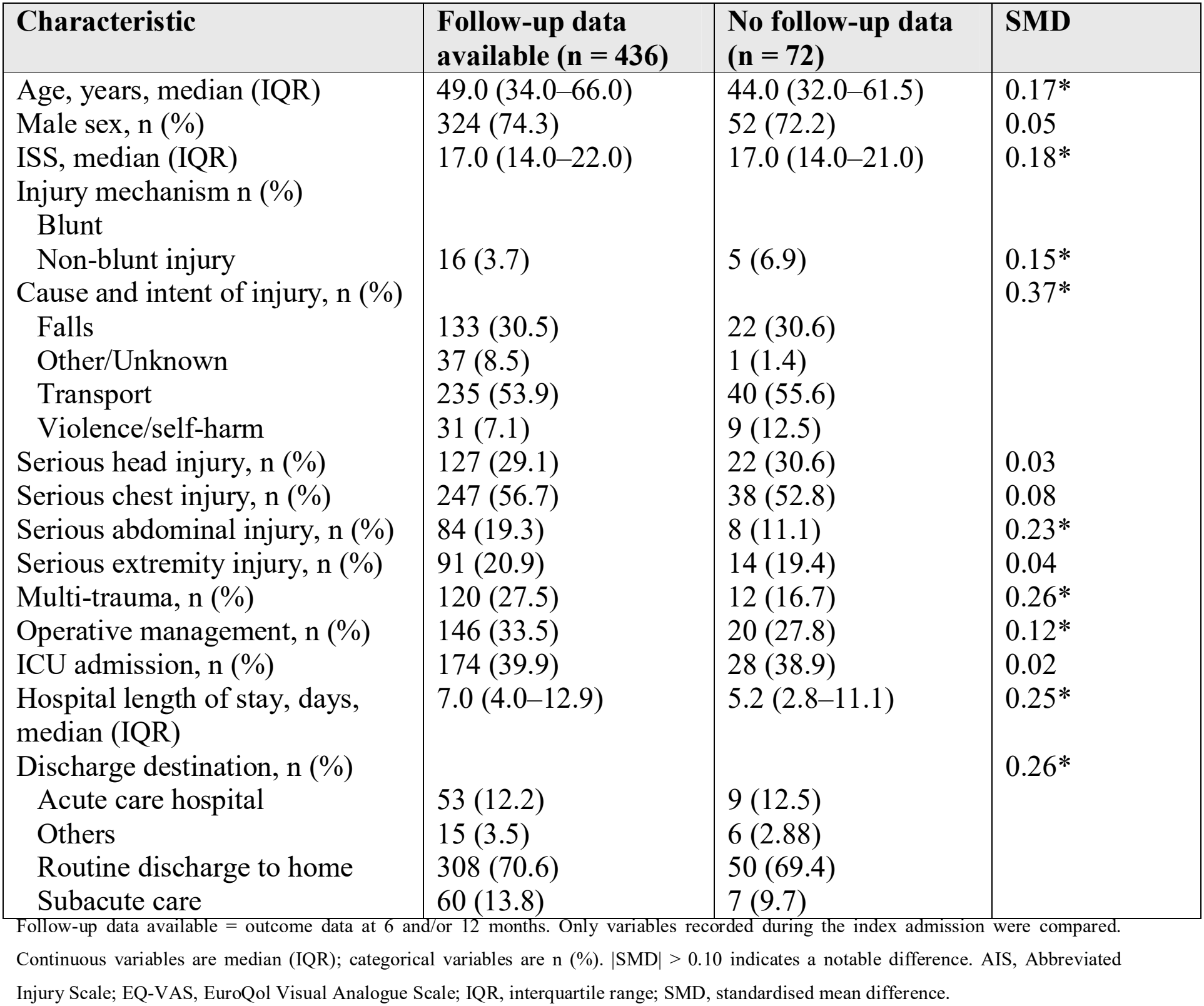
Baseline characteristics of participants with and without follow-up outcome data.

| **Characteristic** | **Follow-up data available (n = 436)** | **No follow-up data (n = 72)** | **SMD** |
|---|---|---|---|
| Age, years, median (IQR) | 49.0 (34.0–66.0) | 44.0 (32.0–61.5) | 0.17* |
| Male sex, n (%) | 324 (74.3) | 52 (72.2) | 0.05 |
| ISS, median (IQR) | 17.0 (14.0–22.0) | 17.0 (14.0–21.0) | 0.18* |
| Injury mechanism n (%) |  |  |  |
| Blunt |  |  |  |
| Non-blunt injury | 16 (3.7) | 5 (6.9) | 0.15* |
| Cause and intent of injury, n (%) |  |  | 0.37* |
| Falls | 133 (30.5) | 22 (30.6) |  |
| Other/Unknown | 37 (8.5) | 1 (1.4) |  |
| Transport | 235 (53.9) | 40 (55.6) |  |
| Violence/self-harm | 31 (7.1) | 9 (12.5) |  |
| Serious head injury, n (%) | 127 (29.1) | 22 (30.6) | 0.03 |
| Serious chest injury, n (%) | 247 (56.7) | 38 (52.8) | 0.08 |
| Serious abdominal injury, n (%) | 84 (19.3) | 8 (11.1) | 0.23* |
| Serious extremity injury, n (%) | 91 (20.9) | 14 (19.4) | 0.04 |
| Multi-trauma, n (%) | 120 (27.5) | 12 (16.7) | 0.26* |
| Operative management, n (%) | 146 (33.5) | 20 (27.8) | 0.12* |
| ICU admission, n (%) | 174 (39.9) | 28 (38.9) | 0.02 |
| Hospital length of stay, days, median (IQR) | 7.0 (4.0–12.9) | 5.2 (2.8–11.1) | 0.25* |
| Discharge destination, n (%) |  |  | 0.26* |
| Acute care hospital | 53 (12.2) | 9 (12.5) |  |
| Others | 15 (3.5) | 6 (2.88) |  |
| Routine discharge to home | 308 (70.6) | 50 (69.4) |  |
| Subacute care | 60 (13.8) | 7 (9.7) |  |

Follow-up data available = outcome data at 6 and/or 12 months. Only variables recorded during the index admission were compared. Continuous variables are median (IQR); categorical variables are n (%). |SMD| > 0.10 indicates a notable difference. AIS, Abbreviated Injury Scale; EQ-VAS, EuroQol Visual Analogue Scale; IQR, interquartile range; SMD, standardised mean difference.

**Supplementary Table 3:** Coefficients (95% CI) of the final models for EQ-5D-5L utility, WHODAS 2.0 and EQ-VAS at 6 and 12 months.

| **Predictor (reference)** | **6 months** |  |  | **12 months** |  |  |
|  | **EQ-5D utility** | **WHODAS** | **EQ-VAS** | **EQ-5D utility** | **WHODAS** | **EQ-VAS** |
|---|---|---|---|---|---|---|
| Sex:Female (Male) |  |  | 3.99 (−0.64 to 8.62) | −0.03 (−0.06 to −0.00) |  |  |
| Age (per 10 years) | 0.00 (−0.01 to 0.02) | 0.00 (−1.90 to 1.91) |  |  |  |  |
| Education: Primary (Tertiary) | −0.08 (−0.17 to 0.01) | 6.71 (−4.34 to 17.76) | −2.77 (−10.88 to 5.34) |  | 9.36 (1.67 to 17.06) | −5.71 (−13.02 to 1.59) |
| Education: Secondary (Tertiary) | −0.05 (−0.10 to −0.00) | 3.47 (−2.39 to 9.34) | −6.03 (−10.33 to −1.72) |  | −0.38 (−4.33 to 3.58) | −4.15 (−7.85 to −0.46) |
| Relationship: Partnered, not cohabiting | −0.05 (−0.16 to 0.06) | −0.78 (−13.53 to 11.98) |  |  |  |  |
| Relationship: Previously married | −0.10 (−0.17 to −0.04) | 7.07 (−0.38 to 14.53) |  |  |  |  |
| Relationship: Never married | 0.01 (−0.04 to 0.07) | −1.84 (−8.94 to 5.25) |  |  |  |  |
| Pre-injury EQ-VAS (per 10 units) | 0.02 (0.01 to 0.03) | −2.80 (−4.27 to −1.33) | 5.09 (3.99 to 6.19) | 0.01 (0.00 to 0.01) | −0.52 (−1.74 to 0.69) | 2.44 (1.37 to 3.51) |
| Pre-injury work: No |  | 4.43 (−2.42 to 11.28) |  | −0.01 (−0.04 to 0.01) |  |  |
| Mechanism: Non-blunt |  | 12.75 (−2.02 to 27.52) | −17.70 (−30.66 to −4.74) |  |  |  |
| Injury type: Transport | 0.04 (−0.02 to 0.09) |  | −0.24 (−4.89 to 4.41) |  |  |  |
| Injury type: Violence/self-harm | 0.09 (0.00 to 0.17) |  | 3.32 (−6.46 to 13.10) |  |  |  |
| Injury type: Other/Unknown | 0.02 (−0.07 to 0.11) |  | 3.69 (−4.21 to 11.60) |  |  |  |
| ISS (per 5 units) | −0.02 (−0.03 to −0.00) | 1.06 (−0.90 to 3.03) | −1.34 (−2.75 to 0.07) |  | 0.75 (−0.52 to 2.02) |  |
| Extremity AIS ≥3 | −0.09 (−0.15 to −0.02) | 10.49 (3.11 to 17.87) | −6.48 (−11.77 to −1.19) | −0.04 (−0.07 to −0.01) |  |  |
| Abdomen AIS ≥3 | 0.04 (−0.01 to 0.10) |  | 3.17 (−2.29 to 8.63) |  |  |  |
| Multi-trauma |  | 4.86 (−2.67 to 12.40) | −1.74 (−7.55 to 4.07) | −0.02 (−0.05 to 0.01) |  |  |
| Operative intervention | −0.06 (−0.12 to −0.00) | 3.47 (−3.43 to 10.36) |  |  |  | −0.73 (−4.61 to 3.15) |
| ICU admission | 0.07 (0.01 to 0.12) | −6.58 (−13.47 to 0.31) |  | −0.03 (−0.06 to −0.00) | 2.67 (−1.97 to 7.31) |  |
| Hospital length of stay (per 14 days) | −0.03 (−0.06 to −0.01) | 5.33 (1.73 to 8.93) | −1.96 (−4.61 to 0.69) |  | 1.43 (−1.00 to 3.86) |  |
| Discharge: Rehabilitation | 0.02 (−0.05 to 0.09) | 2.30 (−8.09 to 12.69) | 4.80 (−2.95 to 12.55) |  |  | 1.18 (−4.95 to 7.32) |
| Discharge: Other | −0.15 (−0.23 to −0.08) | 18.38 (10.27 to 26.48) | −8.73 (−14.63 to −2.83) |  |  | 0.21 (−5.30 to 5.72) |
| Residential: Home with care |  |  |  | −0.01 (−0.04 to 0.03) | 5.60 (−0.85 to 12.05) | −4.11 (−9.86 to 1.63) |
| Residential: Rehab/hospital |  |  |  | −0.14 (−0.21 to −0.07) | 0.39 (−11.06 to 11.84) | −10.08 (−20.19 to 0.02) |
| Residential: Other |  |  |  | 0.03 (−0.07 to 0.13) | −16.69 (−34.60 to 1.23) | 0.25 (−15.74 to 16.25) |
| Pain score at 6m (NRS 0–10) |  |  |  | −0.01 (−0.01 to −0.00) | 0.85 (−0.00 to 1.70) | −1.68 (−2.44 to −0.92) |
| EQ-5D utility (0–1) |  |  |  |  | −14.00 (−27.63 to −0.37) | 34.64 (24.71 to 44.58) |
| WHODAS (per 10 units) |  |  |  | −0.03 (−0.03 to −0.02) | 5.83 (4.82 to 6.85) |  |

Reference categories were male sex, tertiary education, married/de facto, pre-injury employment, blunt injury, falls, discharge home, and home without care. Continuous predictors were scaled as indicated. Pain was measured on the 0-10 NRS. Six-month predictors were used only for 12-month outcome models. AIS = Abbreviated Injury Scale; ICU = intensive care unit; ISS = Injury Severity Score; NRS = numerical rating scale.

**Supplementary Table 4:** Optimism-corrected performance of the 6-month models in sensitivity.

| **Outcome** | **Analysis** | **n** | **R<sup>2</sup> (%)** | **RMSE** | **Calibration slope** |
|---|---|---|---|---|---|
| **EQ-5D-5L utility** | Primary analysis | 413 | 16.1 | 0.23 | 0.85 |
|  | Age ≥55 years | 188 | 13.2 | 0.27 | 1.10 |
|  | Excluding short hospital stay (LOS >2 days) | 381 | 15.7 | 0.23 | 0.83 |
|  | Self-report only (proxy excluded) | 364 | 14.9 | 0.22 | 0.83 |
|  | More severe injury (ISS ≥16) | 259 | 16.9 | 0.24 | 0.81 |
|  | Complete-case analysis (no predictor imputation) | 395 | 11.4 | 0.23 | 0.91 |
| **EQ-VAS** | Primary analysis | 413 | 22.2 | 20.62 | 0.91 |
|  | Age ≥55 years | 188 | 16.5 | 24.27 | 1.22 |
|  | Excluding short hospital stay (LOS >2 days) | 381 | 21.7 | 20.76 | 0.91 |
|  | Self-report only (proxy excluded) | 364 | 21.4 | 20.11 | 0.90 |
|  | More severe injury (ISS ≥16) | 259 | 18.5 | 21.47 | 0.86 |
|  | Complete-case analysis (no predictor imputation) | 392 | 15.5 | 22.97 | 1.02 |
| **WHODAS 2.0** | Primary analysis | 413 | 18.3 | 27.42 | 0.89 |
|  | Age ≥55 years | 188 | 14.5 | 30.44 | 1.23 |
|  | Excluding short hospital stay (LOS >2 days) | 381 | 16.2 | 27.48 | 0.87 |
|  | Self-report only (proxy excluded) | 364 | 16.3 | 27.27 | 0.87 |
|  | More severe injury (ISS ≥16) | 259 | 17.3 | 27.33 | 0.84 |
|  | Complete-case analysis (no predictor imputation) | 396 | 13.3 | 28.13 | 0.94 |

All estimates are optimism-corrected by bootstrap internal validation; sensitivity models were not externally validated. Complete-case analyses excluded patients with any missing candidate predictor. Root mean square error; ISS, Injury Severity Score; length of hospital stay.

**Supplementary Figure 1:**
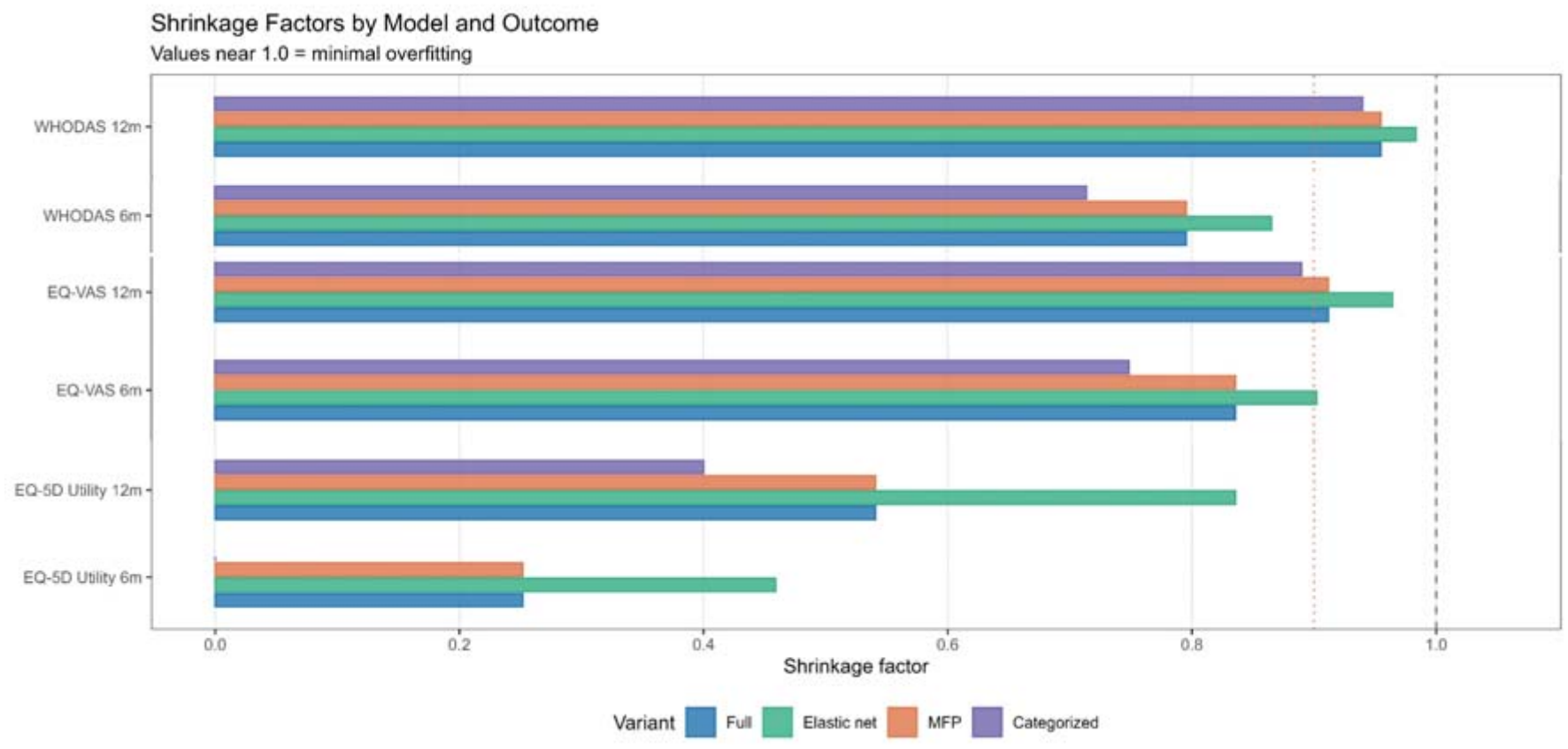
Shrinkage factors by model variant and outcome at 6 and 12 months post-discharge Values near 1.0 indicate little overfitting; the dashed line marks 1.0 and the dotted line 0.9. EuroQol visual analogue scale; WHODAS, World Health Organisation Disability Assessment Schedule

**Supplementary Figure 2:**
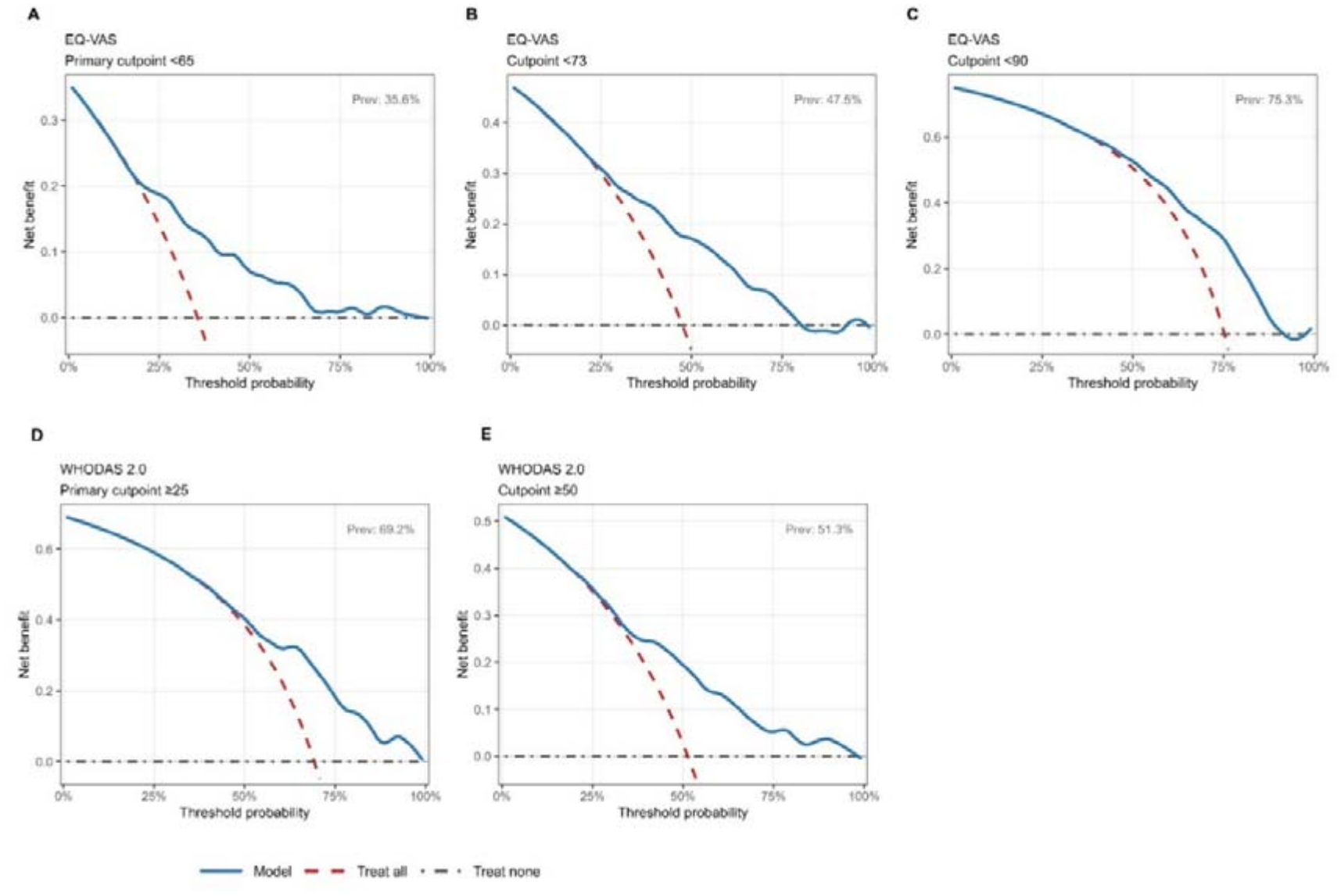
Decision curve analysis of the 6-month models at alternative outcome cut points EuroQol visual analogue scale: primary < 65 (A), alternatives < 73 and < 90 (B–C). World Health Organisation Disability Assessment Schedule 2.0: primary ≥ 25 (D), alternative ≥ 50 (E). Outcome prevalence is shown in each panel.

**Supplementary Figure 3:**
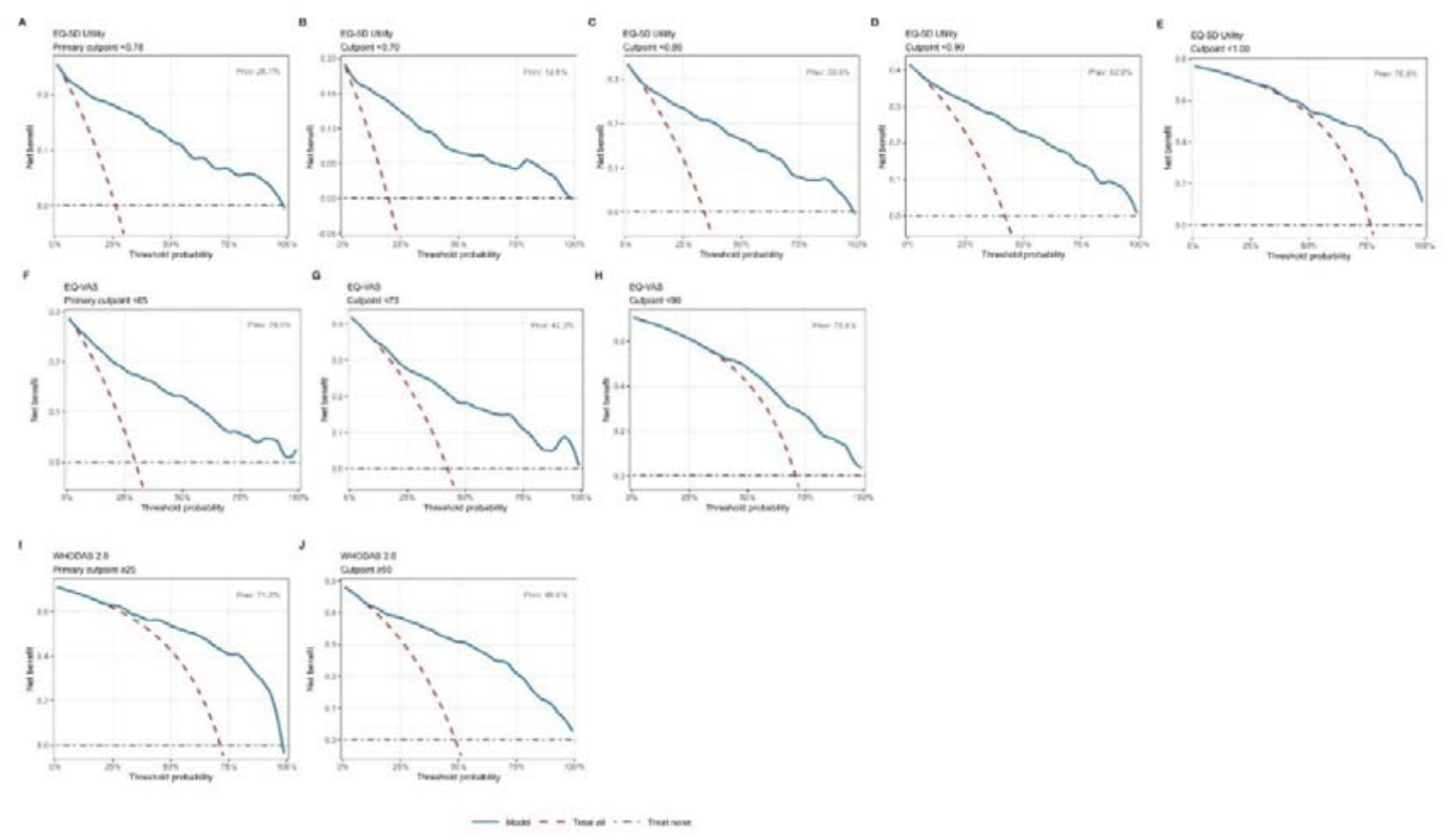
Decision curve analysis of the 12-month models at alternative outcome cut points EuroQol 5-Dimension 5-Level utility: primary < 0.78 (A); alternatives < 0.70, < 0.86, < 0.90, < 1.00 (B–E). EuroQol visual analogue scale: primary < 65 (F); alternatives < 73 and < 90 (G–H). World Health Organisation Disability Assessment Schedule 2.0: primary ≥ 25 (I); alternative ≥ 50 (J). Prevalence appears in each pane.

## TRIPOD+AI Checklist — Version: 11-January-2024

Title: Predicting Health-Related Quality of Life and Disability at 6 and 12 Months Post-Discharge Following Major Trauma: A Model Development and Internal Validation Study

| **Section/Topic** | **Item** | **Development/ Evaluation<sup>1</sup>** | **Checklist item** | **Reported on page** |
|---|---|---|---|---|
| **TITLE** |  |  |  |  |
| ***Title*** | 1 | D;E | Identify the study as developing or evaluating the performance of a multivariable prediction model, the target population, and the outcome to be predicted | 1 |
| **ABSTRACT** |  |  |  |  |
| ***Abstract*** | 2 | D;E | See TRIPOD+AI for Abstracts checklist | 2 |
| **INTRODUCTION** |  |  |  |  |
| ***Background*** | 3a | D;E | Explain the healthcare context (including whether diagnostic or prognostic) and rationale for developing or evaluating the prediction model, including references to existing models | 4-5 |
|  | 3b | D;E | Describe the target population and the intended purpose of the prediction model in the context of the care pathway, including its intended users (e.g., healthcare professionals, patients, public) | 5 |
|  | 3c | D;E | Describe any known health inequalities between sociodemographic groups | 5 |
| ***Objectives*** | 4 | D;E | Specify the study objectives, including whether the study describes the development or validation of a prediction model (or both) | 5 |
| **METHODS** |  |  |  |  |
| ***Data*** | 5a | D;E | Describe the sources of data separately for the development and evaluation datasets (e.g., randomised trial, cohort, routine care or registry data), the rationale for using these data, and the representativeness of the data | 5 |
|  | 5b | D;E | Specify the dates of the collected participant data, including start and end of participant accrual; and, if applicable, end of follow-up | 5 |
| ***Participants*** | 6a | D;E | Specify key elements of the study setting (e.g., primary care, secondary care, general population) including the number and location of centres | 5 |
|  | 6b | D;E | Describe the eligibility criteria for study participants | 5 |
|  | 6c | D;E | Give details of any treatments received, and how they were handled during model development or evaluation, if relevant | NA |
| ***Data preparation*** | 7 | D;E | Describe any data pre-processing and quality checking, including whether this was similar across relevant sociodemographic groups | 5 |
| ***Outcome*** | 8a | D;E | Clearly define the outcome that is being predicted and the time horizon, including how and when assessed, the rationale for choosing this outcome, and whether the method of outcome assessment is consistent across sociodemographic groups | 6 |
|  | 8b | D;E | If outcome assessment requires subjective interpretation, describe the qualifications and demographic characteristics of the outcome assessors | 6 |
|  | 8c | D;E | Report any actions to blind assessment of the outcome to be predicted | NA |
| ***Predictors*** | 9a | D | Describe the choice of initial predictors (e.g., literature, previous models, all available predictors) and any pre-selection of predictors before model building | 6 |
|  | 9b | D;E | Clearly define all predictors, including how and when they were measured (and any actions to blind assessment of predictors for the outcome and other predictors) | 5 |
|  | 9c | D;E | If predictor measurement requires subjective interpretation, describe the qualifications and demographic characteristics of the predictor assessors | NA |
| ***Sample size*** | 10 | D;E | Explain how the study size was arrived at (separately for development and evaluation), and justify that the study size was sufficient to answer the research question. Include details of any sample size calculation | 6 |
| ***Missing data*** | 11 | D;E | Describe how missing data were handled. Provide reasons for omitting any data | 7 |
| ***Analytical methods*** | 12a | D | Describe how the data were used (e.g., for development and evaluation of model performance) in the analysis, including whether the data were partitioned, considering any sample size requirements | 7-8 |
|  | 12b | D | Depending on the type of model, describe how predictors were handled in the analyses (functional form, rescaling, transformation, or any standardisation). | 5-6 |
|  | 12c | D | Specify the type of model, rationale<sup>2</sup>, all model-building steps, including any hyperparameter tuning, and method for internal validation | 7-9 |
|  | 12d | D;E | Describe if and how any heterogeneity in estimates of model parameter values and model performance was handled and quantified across clusters (e.g., hospitals, countries). See TRIPOD-Cluster for additional considerations<sup>3</sup> | 7-9 |
|  | 12e | D;E | Specify all measures and plots used (and their rationale) to evaluate model performance (e.g., discrimination, calibration, clinical utility) and, if relevant, to compare multiple models | 7-9 |
|  | 12f | E | Describe any model updating (e.g., recalibration) arising from the model evaluation, either overall or for particular sociodemographic groups or settings | 7-9 |
|  | 12g | E | For model evaluation, describe how the model predictions were calculated (e.g., formula, code, object, application programming interface) | 9 |
| ***Class imbalance*** | 13 | D;E | If class imbalance methods were used, state why and how this was done, and any subsequent methods to recalibrate the model or the model predictions | NA |
| ***Fairness*** | 14 | D;E | Describe any approaches that were used to address model fairness and their rationale |  |
| ***Model output*** | 15 | D | Specify the output of the prediction model (e.g., probabilities, classification). Provide details and rationale for any classification and how the thresholds were identified | 9 |
| ***Training versus evaluation*** | 16 | D;E | Identify any differences between the development and evaluation data in a healthcare setting, eligibility criteria, outcome, and predictors | NA |
| ***Ethical approval*** | 17 | D;E | Name the institutional research board or ethics committee that approved the study and describe the participant-informed consent or the ethics committee waiver of informed consent |  |
| **OPEN SCIENCE** |  |  |  |  |
| ***Funding*** | 18a | D;E | Give the source of funding and the role of the funders for the present study | 27 |
| ***Conflicts of interest*** | 18b | D;E | Declare any conflicts of interest and financial disclosures for all authors | 27 |
| ***Protocol*** | 18c | D;E | Indicate where the study protocol can be accessed or state that a protocol was not prepared | NA |
| ***Registration*** | 18d | D;E | Provide registration information for the study, including register name and registration number, or state that the study was not registered | NA |
| ***Data sharing*** | 18e | D;E | Provide details of the availability of the study data | NA |
| ***Code sharing*** | 18f | D;E | Provide details of the availability of the analytical code□ | NA |
| **PATIENT & PUBLIC INVOLVEMENT** |  |  |  |  |
| ***Patient & Public Involvement*** | 19 | D;E | Provide details of any patient and public involvement during the design, conduct, reporting, interpretation, or dissemination of the study or state no involvement. | NA |
| **RESULTS** |  |  |  |  |
| ***Participants*** | 20a | D;E | Describe the flow of participants through the study, including the number of participants with and without the outcome and, if applicable, a summary of the follow-up time. A diagram may be helpful. | 11 |
|  | 20b | D;E | Report the characteristics overall and, where applicable, for each data source or setting, including the key dates, key predictors (including demographics), treatments received, sample size, number of outcome events, follow-up time, and amount of missing data. A table may be helpful. Report any differences across key demographic groups. | 11-22 |
|  | 20c | E | For model evaluation, show a comparison with the development data of the distribution of important predictors (demographics, predictors, and outcome). | NA |
| ***Model development*** | 21 | D;E | Specify the number of participants and outcome events in each analysis (e.g., for model development, hyperparameter tuning, model evaluation) | 11 |
| ***Model specification*** | 22 | D | Provide details of the full prediction model (e.g., formula, code, object, application programming interface) to allow predictions in new individuals and to enable third-party evaluation and implementation, including any restrictions to access or re-use (e.g., freely available, proprietary)□ | 11-22 |
| ***Model performance*** | 23a | D;E | Report model performance estimates with confidence intervals, including for any key subgroups (e.g., sociodemographic). Consider plots to aid presentation. | 11-22 |
|  | 23b | D;E | If examined, report results of any heterogeneity in model performance across clusters. See TRIPOD Cluster for additional details<sup>3</sup>. | 11-22 |
| ***Model updating*** | 24 | E | Report the results from any model updating, including the updated model and subsequent performance | NA |
| **DISCUSSION** |  |  |  |  |
| ***Interpretation*** | 25 | D;E | Give an overall interpretation of the main results, including issues of fairness in the context of the objectives and previous studies | 23-26 |
| ***Limitations*** | 26 | D;E | Discuss any limitations of the study (such as a non-representative sample, sample size, overfitting, missing data) and their effects on any biases, statistical uncertainty, and generalizability | 26 |
| ***Usability of the model in the context of current care*** | 27a | D | Describe how poor quality or unavailable input data (e.g., predictor values) should be assessed and handled when implementing the prediction model | 26 |
|  | 27b | D | Specify whether users will be required to interact in the handling of the input data or use of the model, and what level of expertise is required of users | 26 |
|  | 27c | D;E | Discuss any next steps for future research, with a specific view to applicability and generalizability of the model | 26 |

*<sup>1</sup> D=items relevant only to the development of a prediction model; E=items relating solely to the evaluation of a prediction model; D;E=items applicable to both the development and evaluation of a prediction model*
*<sup>2</sup> Separately for all model building approaches.*
*<sup>3</sup> TRIPOD-Cluster is a checklist of reporting recommendations for studies developing or validating models that explicitly account for clustering or explore heterogeneity in model performance (e.g., at different hospitals or centres). Debray et al, BMJ 2023; 380: e071018 [DOI: 10.1136/bmj-2022-071018]*
*□ This relates to the analysis code, for example, any data cleaning, feature engineering, model building, evaluation.*
*□ This relates to the code to implement the model to get estimates of risk for a new individual.*
*From: Collins GS, Moons KGM, Dhiman P, et al. BMJ 2024;385:e078378. doi:10.1136/bmj-2023-078378*

